# Chorioamnionitis and maternal body mass index modulate the activin-inhibin-follistatin system in preterm placentae

**DOI:** 10.64898/2026.12.26.26371500

**Authors:** Nycolle I. S. Souza, Luana A. B. Silva, Bruno G. Anjos, Cherley B. V. Andrade, Hailey Scott, Alice M. Ribeiro, Fernando M. Reis, Kristin L. Connor, Enrrico Bloise

## Abstract

Placental vascular dysfunction and suboptimal pre-pregnancy body mass index (BMI) increase risk of preterm birth (PTB). The activin-inhibin-follistatin system (AIFS) regulates placental vasculogenesis, proliferation, differentiation and pro-inflammatory responses. We hypothesized that PTB and BMI differentially modulate placental AIFS. Human placentae (n=79) from PTB pregnancies with (PTC; n=25) or without chorioamnionitis (PT; n=27), or term gestation (n=27), stratified by BMI [underweight (UW), normal weight (NW), overweight (OW), and obesity (OB)], underwent AIFS and MCM-7 (proliferation marker) immunohistochemical analyses and immunoreactivity (ir) quantification. Previously published matched placental inflammation data were used for correlation analyses (n=63). In PTC, βA-activin-ir was reduced in the syncytiotrophoblast, connective tissue and fetal blood vessels (FBV) compared to term. α-Inhibin-ir increased in PT versus term and in PTC compared to term. PTC showed reduced-ir in the syncytiotrophoblast compared with PT/term. Follistatin-ir in syncytiotrophoblast and connective, was higher in UW versus NW-term placentas but reduced in OW/OB versus NW-PT. PTC also exhibited reduced follistatin-ir, particularly in the syncytiotrophoblast and connective tissue. MCM-7-ir was higher in PTC versus PT. βA-activin-ir positively correlated with MCM-7 in the syncytiotrophoblast, connective, and FBV, while α-inhibin and follistatin-ir correlated positively with MCM-7 in the syncytiotrophoblast. α-Inhibin-ir in the syncytiotrophoblast correlated negatively with inflammation in PT. Principal component analysis showed that PTC placentas clustered together, characterized by higher inflammation, increased proliferation, and lower βA-activin/follistatin-immunoreactivity, regardless of maternal BMI. We conclude that placental inflammation and maternal BMI impact the AIFS expression pattern and that these changes may be importantly involved in the mechanisms leading to PTB.

## 1. INTRODUCTION

Placental development and function are regulated by locally produced growth factors, including activins and inhibins [1]. Activins signal through type I and type II serine/threonine kinase receptors and activate SMAD-dependent pathways involved in biological processes such as angiogenesis, and inflammatory responses. Inhibins antagonize activin signaling, whereas follistatin binds and neutralizes activins prior to their receptor binding. Together, these proteins form the activin-inhibin-follistatin system (AIFS) [1]. Given that AIFS is highly regulable and involved in processes of cell proliferation, differentiation and inflammatory responses in various organs, including the placenta [1,2], it is possible that AIFS deregulation may be involved in the pathogenesis of preterm birth (PTB).

Localization of activin dimers and receptors has been described in the syncytiotrophoblast, cytotrophoblast, and fetal membranes, as well as in endothelial cells of the decidua and placental villi [3–5]. Activin A, formed by the association of two activin-βA subunits, regulates trophoblast proliferation, differentiation, invasion, placental vascular remodeling, and inflammatory responses, playing a key role in placental development and pregnancy maintenance [1]. Activin dimers and their receptors are also present in the umbilical vein, suggesting a role for activin signaling in the fetal vascular compartment [6,7]. The placenta represents the major source of maternal circulating activins and inhibins during pregnancy, and their altered levels have been associated with complications including preeclampsia, PTB, chorioamnionitis, intrauterine growth restriction (IUGR), gestational diabetes, and placental insufficiency [8,9]. Experimental and clinical evidence strongly supports a role for activin A in placental and fetal membrane inflammatory responses, as placentas from pregnancies complicated by preterm premature rupture of membranes (pPROM) and acute chorioamnionitis have increased activin A mRNA expression; whereas lipopolysaccharide endotoxin increases placental activin A dimer output [10], showing activins are responsive to infective stimuli [11]. Furthermore, the role of activin A in parturition-related pathways is supported by the fact that placental and maternal activin A levels increase during late-term pregnancy and labor [12].

Nutrients shape placental function; therefore, maternal diet and metabolic status are critical determinants of placental and fetal development. A suboptimal maternal body mass index (BMI) is associated with increased systemic and local low-grade inflammation (meta-inflammation), which can impair placental vasculogenesis, compromise syncytiotrophoblast integrity, and activate parturition-related pathways at the maternal-fetal interface, increasing PTB risk [13,14]. PTB remains the leading cause of death among children under five years of age worldwide, affecting approximately 13.4 million births annually [15]. In addition, early inflammatory processes in the maternal-fetal interface such as chorioamnionitis [16] may lead to PTB, and represent an important risk factor for several neonatal complications, including cerebral palsy, necrotizing enterocolitis and patent ductus arteriosus [17,18]. In addition, pre-gestational maternal obesity and meta-inflammation have been associated with placental disorders such as chronic villitis [19], altered villous maturation, and increased occurrence of atheromas and villous infarcts [20]. Recent evidence further suggests that pregnancies complicated by overweight or obesity exhibit increased placental immaturity and hypercapillarization, whereas PTB pregnancies with chorioamnionitis show placental hypermaturity, reduced fetal capillary volumetric proportion, and increased villous stromal content, supporting the concept that inflammatory and metabolic stressors profoundly alter placental development and vascular remodeling [21].

Placental inflammation and meta-inflammation may therefore represent a key mechanistic link between maternal metabolic dysregulation and adverse pregnancy outcomes, particularly among pregnancies complicated by maternal overweight or obesity, where increased inflammatory burden has been associated with reduced placental efficiency, poorer neonatal adaptation, and increased PTB risk [22]. Importantly, not all pregnancies complicated by maternal overweight or obesity develop adverse outcomes, suggesting heterogeneity in placental inflammatory and adaptive responses that may underlie susceptibility to placental dysfunction and PTB [22].

Emerging evidence suggests that the AIFS may represent an important molecular interface between metabolic and inflammatory signaling in the placenta. Maternal obesity has been associated with reduced placental expression of *INHA* and *INHBA* [23], while proinflammatory cytokines have been shown to modulate activin A and inhibin A secretion by human villous trophoblasts [24]. In addition, the AIFS has been implicated in maternal lipid and glucose metabolism, fetal growth, and neonatal adiposity, with pregnancies complicated by gestational diabetes exhibiting reduced circulating follistatin levels and altered metabolic regulation [25,26].

Furthermore, dysregulated placental activin A expression has been associated with inflammatory and vascular placental disorders, reinforcing its potential role in placental adaptation to adverse intrauterine conditions [9,27]. Interestingly, altered placental activin A expression has also been reported in severe placental dysfunction states such as fetal death, supporting a context-dependent role for activin signaling in placental inflammatory, proliferative, and vascular adaptive responses [27,28]. Together, these findings suggest that maternal nutritional imbalance and inflammation may directly influence placental AIFS expression, potentially contributing to abnormal placental remodeling and increased PTB risk.

Despite growing evidence linking metabolic and inflammatory disturbances to placental dysfunction, their specific effects on placental AIFS expression remain poorly understood. Given the strong association between maternal BMI, placental inflammation, and adverse perinatal outcomes, understanding how these factors modulate placental AIFS may provide important insights into the mechanisms underlying placental maladaptation to nutritional imbalance and PTB. Therefore, we hypothesized that maternal BMI and PTB differentially modulate placental AIFS.

## 2. MATERIALS AND METHODS

### 2.1. Study design and ethical approval

This study was approved by the Institutional Human Research Ethics Committee (CAAE – 60378316.0.0000.5149), the Mount Sinai Hospital Research Ethics Committee (17-0186-E), the Carleton University Research Ethics Committee (106932) and the Research Ethics Committee of the Federal University of Minas Gerais, Brazil (CAAE – 60378316.0.0000.5149).

### 2.2. Study population / experimental model

A total of 79 human placentas from singleton pregnancies were collected through the BioBank of the Research Centre for Women’s and Infants’ Health (RCWIH) at Mount Sinai Hospital (Toronto, Canada) and classified according to delivered type: preterm with chorioamnionitis (PTC; n=25), preterm without chorioamnionitis (PT; n=27) and term pregnancies (T; n=27). All cases were categorized according to prepregnancy BMI following WHO classifications, except for underweight, which was considered <19 kg/m^2^ due to a low prevalence of underweight women in the study region: underweight (UW; <19.0 kg/m^2^), normal weight (NW; 19.0–24.9 kg/m^2^), overweight (OW; ≥ 25.0-29.9 kg/m^2^) and obesity (OB; ≥ 30.0 kg/m^2^) [29]. The presence of chorioamnionitis was determined by the RCWIH BioBank by identifying suspected cases based on clinical signs and symptoms documented in the patients’ medical records. These cases were subsequently confirmed through histopathological evaluation by a medical pathologist. Only pregnancies without other clinically detectable complications were included [21,30].

### 2.3. Immunohistochemistry (IHC)

Tissue samples were fixed in 4% paraformaldehyde, paraffin-embedded, and sectioned at 5µm. Sections underwent antigen retrieval using Trilogy™ (1:100 in distilled water; Cell Marque; 920P-07, Darmstadt, Germany; 1h), followed by washes in distilled water (5 min, 2x). Endogenous peroxidase activity was blocked with Peroxidase Block (Novolink™ kit, Novocastra; 10 min). After washing in Phosphate-buffered saline solution (PBS, which was used for all wash steps further in the protocol), nonspecific binding was blocked using Protein Block (The Novolink™ kit®, Novocastra Laboratories Ltda., Newcastle, UK; RE7158; 10 min). Sections were incubated overnight at 4 °C with primary antibodies (βA-activin 1:250, SC166503; α-Inhibin 1:100, AB35106-500; Follistatin 1:100, AB203131; MCM-7 1:200, AB52489). The following day, slides were washed and incubated with Post Primary reagent (The Novolink™ kit®, Novocastra Laboratories Ltda., Newcastle, UK; RE7159, 50 min), followed by polymer (The Novolink™ kit®, Novocastra Laboratories Ltda., Newcastle, UK; RE7161, 30 min). Immunoreactivity was visualized using 3,3′-diaminobenzidine (DAB; The Novolink™ kit®, Novocastra Laboratories Ltda., Newcastle, UK; RE7162). Sections were counterstained with Harris hematoxylin, dehydrated in graded alcohols (70 to 100%), cleared in xylene, and mounted with ERV-MOUNT (E-61-05042). Negative controls were performed by replacing the primary antibody with PBS. Immunoreactivity was evaluated in the syncytiotrophoblast, connective tissue, and fetal vessels. Staining area/intensity were scored semi-quantitatively (0-4) as previously described by our group [31–33]. MCM-7 labeling was determined by counting positive nuclei in five random fields (20x), and results were expressed as the percentage of positive nuclei. MCM-7 is a component of the DNA replication licensing complex and is expressed in proliferating cells, being absent in quiescent cells [34]. Immunohistochemical staining was independently evaluated by two observers who were blinded to the clinical groups. Scores were compared between observers, and the final score was determined by consensus. We used an optic microscope (Accu-Scope EXC-400–Path-2FTB) for this analysis.

### 2.4. Statistical analysis

Data were screened for outliers using the ROUT test and for normality using the Shapiro-Wilk test. Analyses were performed according to gestational age groups (PTC, PT, and T), with additional stratification by maternal BMI. Parametric data (normal distribution) were analyzed using one-way ANOVA, whereas non-parametric data were analyzed using the Kruskal-Wallis test, followed by appropriate post hoc analyses (GraphPad Prism 8).

Pearson or Spearman’s correlation analyses were performed, depending on the data was parametric or non-parametric between the percentage of MCM-7-positive nuclei and the area and intensity of βA-activin, α-inhibin, and follistatin immunoreactivity in corresponding placental samples (n=71; PTC, PT, and T groups, stratified by maternal BMI). Additional Pearson or Spearman’s correlation analyses evaluated associations between AIFS immunoreactivity, MCM-7-positive nuclei, and placental inflammation in matched samples (n=63; PTC=19, PT=22, and T=22, stratified by maternal BMI). Placental inflammation scores were obtained from a previous study by our group [22] which quantified nine pro-inflammatory cytokines and chemokines using multiplex immunoassay (Bio-Plex): IL-1β, IL-6, IL-7, IL-8, G-CSF, IFN-γ, MCP-1, MIP-1β, and TNF-α in matched samples. Only samples with complete data for all nine analytes were included in the summary score. Higher inflammation scores indicated greater placental inflammation.

Associations between MCM-7 and placental volumetric proportions were also assessed using individually matched morphometric data obtained from a previous study by our group [21] (n=68). Placental samples were additionally classified according to histopathological maturity (normal, n=44; immature, n=20; hypermature, n=13) based on previously published data [21]. In the Duffley et al study, placental maturity was assessed in H&E-stained sections by an experienced medical pathologist according to the Amsterdam criteria. The area and intensity of βA-activin, α-inhibin, and follistatin immunoreactivity, as well as the number of MCM-7-positive nuclei, were compared across placental maturity categories.

False discovery rate (FDR) correction was applied exclusively to correlation analyses between AIFS markers and placental inflammation using JMP Student Edition 18.2.2. FDR-adjusted q-values were calculated for multiple testing, with q<0.05 considered statistically significant. Principal component analysis (PCA) was performed to explore global patterns of variation in AIFS immunoreactivity across gestational age, maternal BMI, and placental inflammation score (JMP Student Edition v18.2.2). Statistical significance was set at p<0.05.

## 3. RESULTS

### 3.1. Placental βA-activin immunostaining is reduced in preterm birth, particularly with chorioamnionitis

We investigated whether βA-activin immunoreactivity is altered in PTB placentas with and without chorioamnionitis in pregnant people with different BMI (Fig 1-A). When comparing all delivery groups, PTC placentas exhibited a significantly lower βA-activin immunoreactivity area in the syncytiotrophoblast nucleus than PT (p=0.0495) and T (p=0.0046) placentas (Fig 1-H). βA-activin immunoreactivity area was also lower in the connective tissue cytoplasm and fetal vessels in PTC than in T placentas (p=0.0155 and p=0.0005, respectively), as well as in PT compared with T placentas (p=0.013 and p=0.0018, respectively) (Fig 1-H). Similarly, immunoreactivity intensity was reduced in the syncytiotrophoblast nucleus in PTC than in PT (p=0.0149) and T (p=0.0089) (Fig 1-I), and in the syncytiotrophoblast cytoplasm of PT compared with T placentas (p=0.0071) (Fig 1-I). In fetal vessels, PTC placentas also exhibited lower immunoreactivity intensity than T placentas (p=0.029) (Fig 1-I). No statistically significant differences in βA-activin immunoreactivity were observed across maternal BMI categories (Fig 1, B-G) in any of the placental compartments analyzed. Overall, βA-activin immunoreactivity patterns were similar across BMI categories.

**Figure 1.**
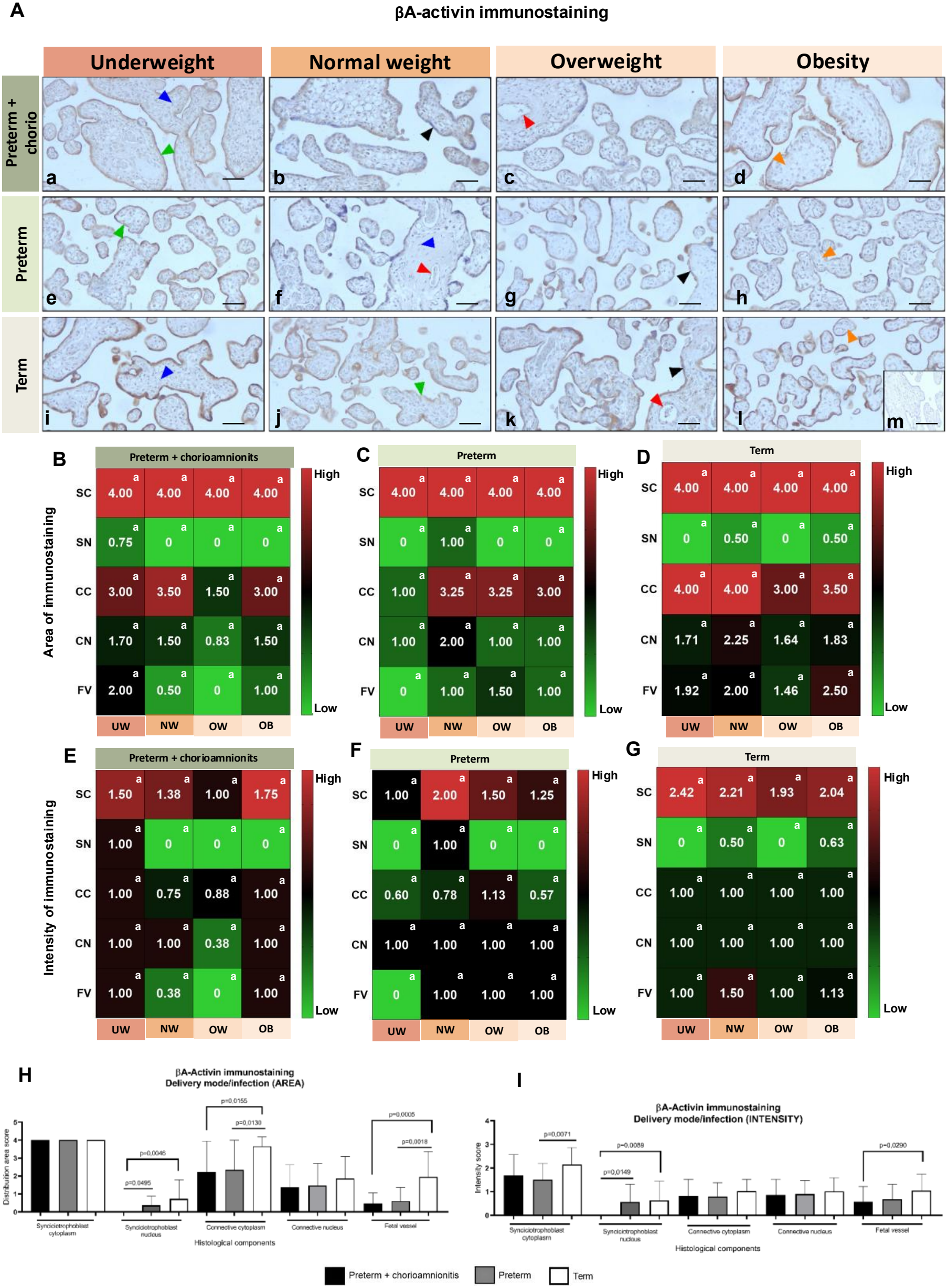
Chorioamnionitis is associated with reduced placental βA-activin immunoreactivity, independent of maternal BMI. (A) Representative placental photomicrographs showing βA-activin immunoreactivity in preterm with chorioamnionitis (PTC; a-d; n=25), preterm without chorioamnionitis (PT; e-h; n=28), and term (T; i-l; n=26) placentae, stratified by maternal BMI: underweight [UW; a (n=5), e (n=5), I (n=6)], normal weight (NW; b (n=8), f (n=8), j (n=6)], overweight (OW; c (n=7), g (n=8), k (n=7)], and obesity (OB; d (n=5), h (n=7), l (n=6)]. Image (m) shows the negative control. Scale bars, 50 μm. Green arrowheads indicate syncytiotrophoblast cytoplasm (SC), black arrowheads syncytiotrophoblast nuclei (SN), orange arrowheads connective tissue cytoplasm (CC), blue arrowheads connective tissue nuclei (CN), and red arrowheads fetal vessels (FV). (B-D) Heatmaps showing βA-activin immunoreactivity area in SC, SN, CC, CN, and FV according to delivery group and BMI. (E-G) Heatmaps showing βA-activin immunoreactivity intensity in the same placental compartments. In B-G, immunoreactivity was scored semi-quantitatively from 0 to 4, with red indicating higher and green indicating lower immunoreactivity. Different lowercase letters (^ab^) indicate statistically significant differences between BMI groups within the corresponding placental compartment. (H) Quantification of βA-activin immunoreactivity intensity across placental compartments according to the delivery group. (I) Quantification of βA-activin immunoreactivity area across placental compartments according to delivery group. Data are presented as mean ± SD. Statistical comparisons were performed using one-way ANOVA or Kruskal–Wallis tests, as appropriate. P-values are shown for significant comparisons; p<0.05 was considered statistically significant.

### 3.2. Placental α-inhibin immunoreactivity is mostly impacted by PTB without chorioamnionitis and by maternal BMI

We investigated whether α-inhibin immunoreactivity is altered in PTB placentas with and without chorioamnionitis in pregnant people with different BMI (Fig 2-A). PT placentas exhibited greater α-inhibin immunoreactivity area in the syncytiotrophoblast cytoplasm than PTC (p=0.0002) and T (p=0.0001) placentas (Fig 2-H). The immunoreactivity area in the syncytiotrophoblast nucleus was also greater in PT than in T placentas (p=0.0065) (Fig 2-H). In fetal vessels, PT placentas exhibited a greater immunoreactivity area than T placentas (p=0.0021) (Fig 2-H). Last, α-inhibin immunoreactivity area in the connective tissue nucleus was greater in PTC than in T placentas (p=0.0031) (Fig 2-H). No significant differences in immunoreactivity intensity were observed among the delivery groups in any of the placental compartments analyzed (Fig 2-I). When comparing maternal BMI categories (Fig 2, B-G), T placentas from UW women exhibited greater α-inhibin immunoreactivity area in the syncytiotrophoblast nucleus (p=0.005) and connective tissue nucleus (p=0.035) than those from NW women (Fig 2-D). No significant differences were observed among maternal BMI categories in PTC or PT placentae.

**Figure 2.**
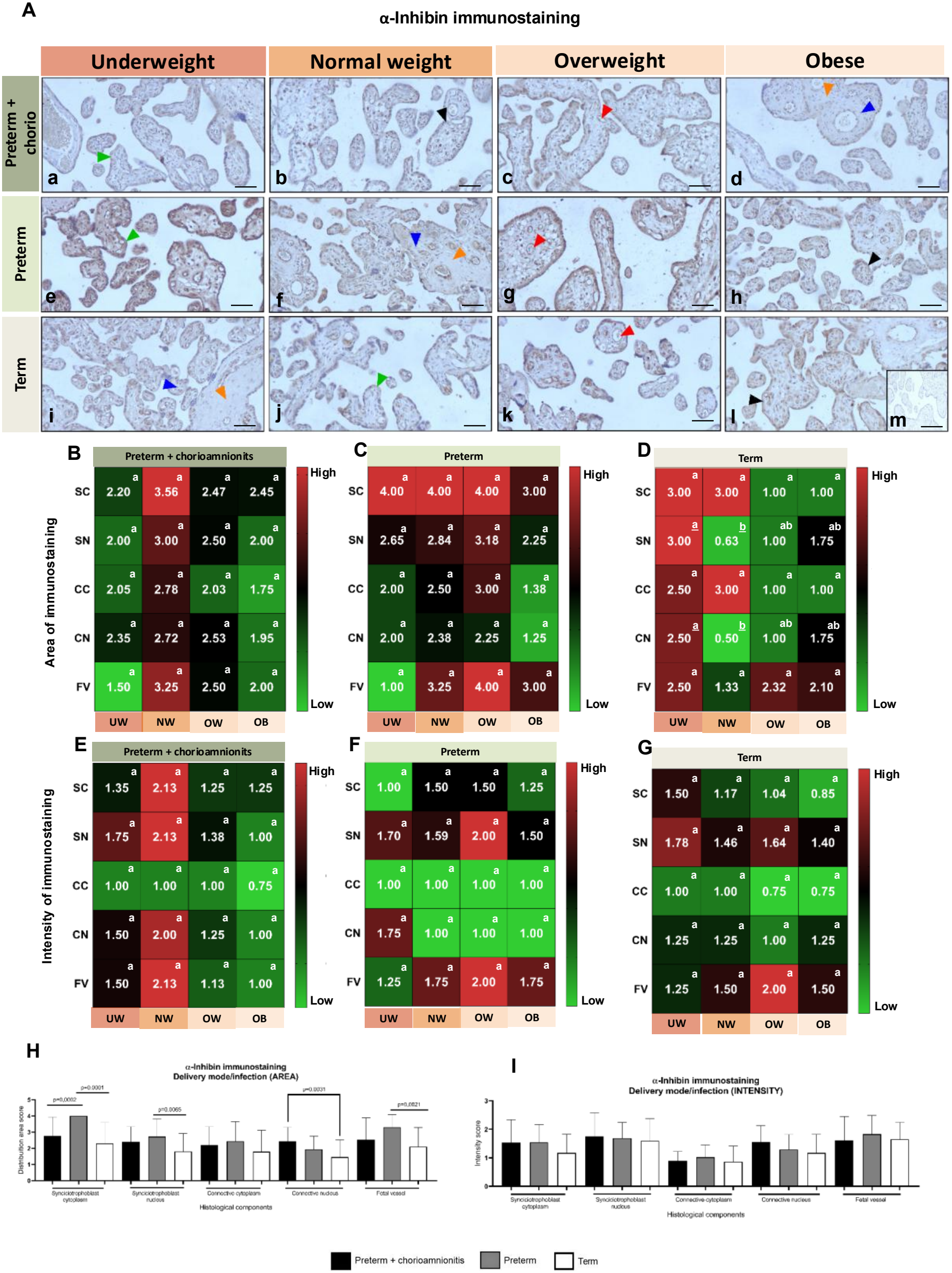
α-Inhibin immunoreactivity is altered in preterm placentae, with additional BMI-related differences in term placentae. (A) Representative placental photomicrographs showing α-inhibin immunoreactivity in preterm with chorioamnionitis (PTC; a-d; n=26), preterm without chorioamnionitis (PT; e-h; n=28), and term (T; i-l; n=26) placentae, stratified by maternal BMI: underweight [UW; a (n=5), e (n=5), I (n=8)], normal weight [NW; b (n=8), f (n=8), j (n=6)], overweight [OW; c (n=8), g (n=7), k (n=7)], and obesity [OB; d (n=5), h (n=8), l (n=6)]. Image (m) shows the negative control. Scale bar, 50 μm. Green arrowheads indicate syncytiotrophoblast cytoplasm (SC), black arrowheads syncytiotrophoblast nuclei (SN), orange arrowheads connective tissue cytoplasm (CC), blue arrowheads connective tissue nuclei (CN), and red arrowheads fetal vessels (FV). (B-D) Heatmaps showing α-inhibin immunoreactivity area in SC, SN, CC, CN, and FV for PTC (B), PT (C), and T (D) placentae across maternal BMI categories. (E-G) Heatmaps showing α-inhibin immunoreactivity intensity in the same placental compartments for PTC (E), PT (F), and T (G) placentae. In B-G, immunoreactivity was scored semi-quantitatively from 0 to 4, with red indicating higher and green indicating lower immunoreactivity. Different lowercase letters (^ab^) indicate statistically significant differences between BMI groups within the corresponding placental compartment. (H, I) Quantification of α-inhibin immunoreactivity area in the different placental compartments across delivery groups. Bars represent the mean ± SD. Significant differences between groups are indicated by p-values. Statistical comparisons were performed using one-way ANOVA or Kruskal-Wallis tests, as appropriate; p<0.05 was considered statistically significant.

### 3.3. Placental follistatin immunoreactivity is reduced by PTB, especially when associated with chorioamnionitis, and by maternal BMI

When comparing delivery groups (Fig 3-A), the follistatin immunoreactivity area was lower in PTC than in T placentas, as well as PT was lower than T (p<0.03) in both the syncytiotrophoblast cytoplasm and nucleus (Fig 3-H). Similarly, the immunoreactivity area in the connective tissue cytoplasm was lower in PTC (p=0.007) and PT (p=0.0028) than in T placentae (Fig 3-H). In the connective tissue nucleus, the immunoreactivity area was lower in PT than in T placentas (p=0.0309) (Fig 3-H). Follistatin immunoreactivity intensity in the syncytiotrophoblast cytoplasm was lower in PTC than in PT (p=0.0036) and T (p=0.0418) placentae, whereas no significant differences were observed in the other placental compartments (Fig 3-I). When maternal BMI categories were compared (Fig 3, B-G), follistatin immunoreactivity intensity in the syncytiotrophoblast cytoplasm was lower in PT placentas from OB women than in those from NW women (p=0.041) (Fig 3-C). In T placentas, immunoreactivity area and intensity in the syncytiotrophoblast nucleus were lower in UW than in NW women (p=0.006 and p=0.004, respectively) (Fig 3-D and G). The immunoreactivity area in the syncytiotrophoblast cytoplasm was also lower in OB than in NW (p=0.0185) and UW (p=0.028) (Fig 3-D). In the connective tissue, immunoreactivity intensity in both the cytoplasm and nucleus was higher in UW than in OB women (p=0.033 and p=0.017, respectively) (Fig 3-G). The immunoreactivity area was higher in UW than in OW women (p=0.016) but lower in OW than in NW women (p=0.026) (Fig 3-D). In fetal vessels, follistatin immunoreactivity was higher in UW than in NW (p=0.024) and OB (p=0.005) women (Fig 3-D). No significant differences were observed among BMI categories in PTC placentas.

**Figure 3.**
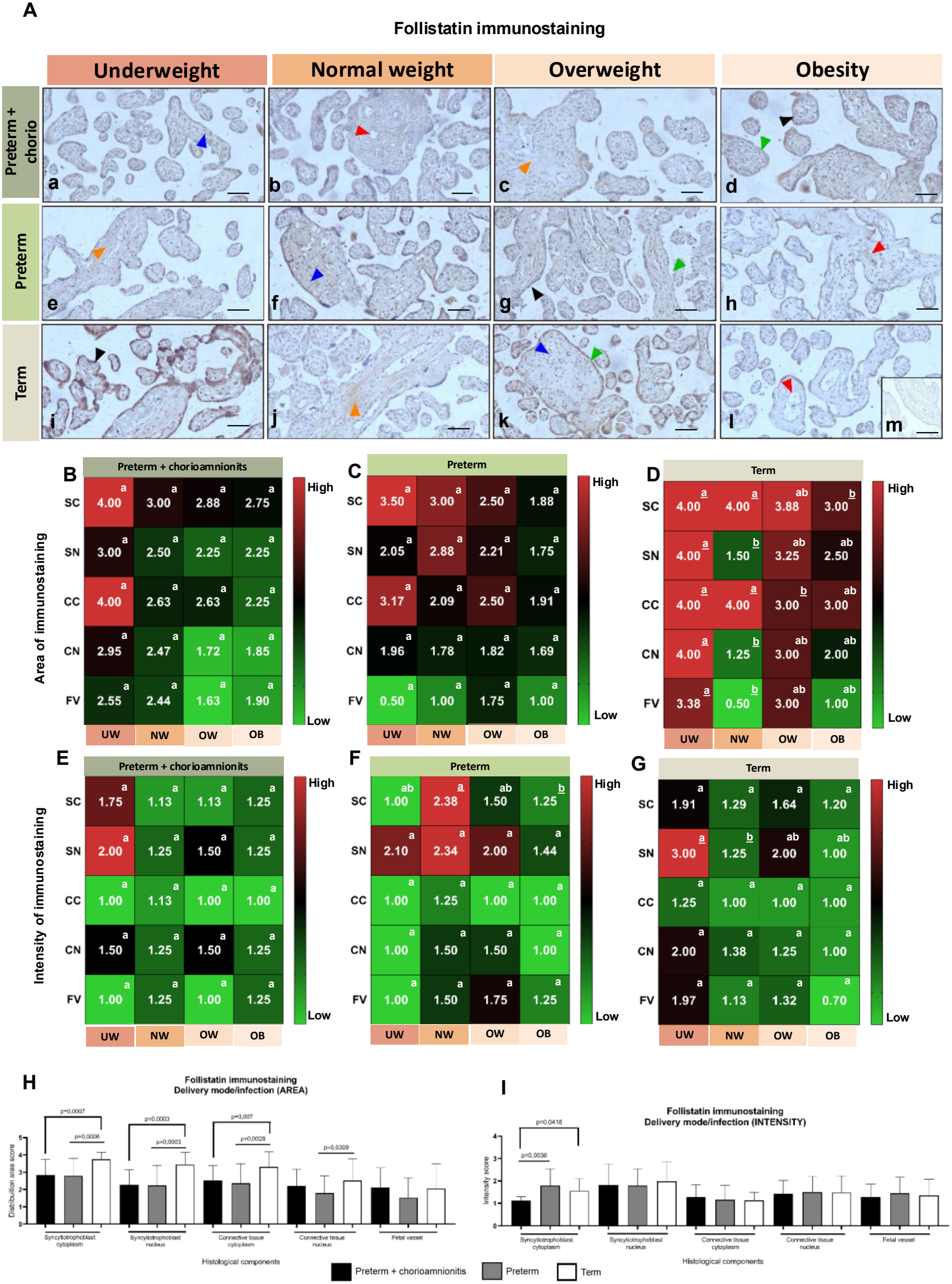
Chorioamnionitis is associated with reduced placental follistatin immunoreactivity, with BMI-related differences in PT and term placentae. (A) Representative placental photomicrographs showing follistatin immunoreactivity in preterm with chorioamnionitis (PTC; a-d; n=26), preterm without chorioamnionitis (PT; e-h; n=28), and term (T; i-l; n=27) placentae, stratified by maternal BMI: underweight [UW; a (n=5), e (n=5), i (n=8)], normal weight [NW; b (n=8), f (n=8), j (n=6)], overweight [OW; c (n=8), g (n=7), k (n=7)], and obesity [OB; d (n=5), h (n=8), l (n=6)]. Image (m) shows the negative control. Scale bar, 50 μm. Green arrowheads indicate syncytiotrophoblast cytoplasm (SC), black arrowheads syncytiotrophoblast nuclei (SN), orange arrowheads connective tissue cytoplasm (CC), blue arrowheads connective tissue nuclei (CN), and red arrowheads fetal vessels (FV). (B-D) Heatmaps showing the follistatin immunoreactivity area in SC, SN, CC, CN, and FV for PTC (B), PT (C), and T (D) placentae across maternal BMI categories. (E-G) Heatmaps showing follistatin immunoreactivity intensity in the same placental compartments for PTC (E), PT (F), and T (G) placentae. In B-G, immunoreactivity was scored semi-quantitatively from 0 to 4, with red indicating higher and green indicating lower immunoreactivity. Different lowercase letters (^ab^) indicate statistically significant differences between BMI groups within the corresponding placental compartment. (H, I) Quantification of follistatin immunoreactivity intensity in the different placental compartments across delivery groups and maternal BMI categories. Bars represent the mean ± SD. Significant differences are indicated by p-values. Statistical comparisons were performed using one-way ANOVA or Kruskal-Wallis tests, as appropriate; p<0.05 was considered statistically significant.

### 3.4. Chorioamnionitis is associated with increased placental proliferative activity

Next, we evaluated placental proliferative activity using the proliferation marker MCM-7 [35,36] and whether activity differed by maternal BMI. MCM-7-positive nuclei were counted in placental tissue, and the percentage of positive nuclei was calculated (Fig 4-A). When comparing delivery groups (Fig 4-C), the percentage of MCM-7-positive nuclei was higher in PTC than in PT placentas (p=0.0005). No significant differences were observed among maternal BMI categories (Fig 4-B).

**Figure 4.**
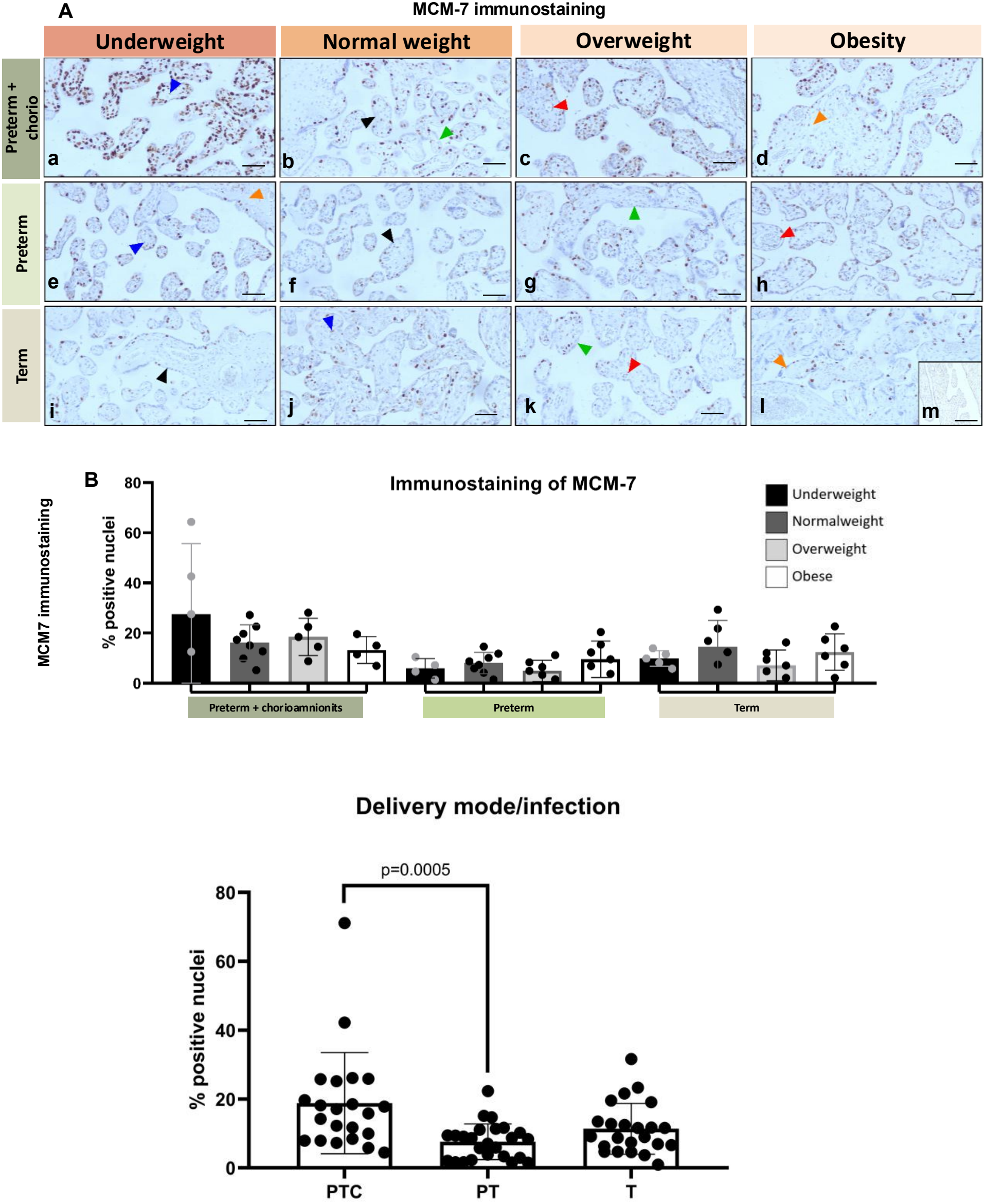
Chorioamnionitis increases placental MCM-7-positive nuclei independent of maternal BMI. (A) Representative placental photomicrographs showing MCM-7 immunoreactivity in placentae from preterm with chorioamnionitis (PTC; a-d; n=21), preterm without chorioamnionitis (PT; e-h; n=22), and term (T; i-l; n=22), stratified by maternal BMI: underweight [UW; a (n=4), e (n=4), i (n=5)], normal weight [NW; b (n=8), f (n=8), j (n=5)], overweight [OW; c (n=5), g (n=6), k (n=6)], and obesity [OB; d (n=4), h (n=4), l (n=6)). Image (m) shows the negative control. Scale bar, 50 μm. Green arrowheads indicate syncytiotrophoblast cytoplasm (SC), black arrowheads syncytiotrophoblast nuclei (SN), orange arrowheads connective tissue cytoplasm (CC), blue arrowheads connective tissue nuclei (CN), and red arrowheads fetal vessels (FV). (B) Percentage of MCM-7-positive nuclei in the analyzed placental compartments according to maternal BMI. (C) Percentage of MCM-7-positive nuclei according to delivery group. MCM-7-positive nuclei were counted in five randomly selected fields at 20× magnification and expressed as the percentage of positive nuclei. Bars represent mean ± SD. Significant differences between groups are indicated by p-values. Statistical comparisons were performed using one-way ANOVA or Kruskal-Wallis tests, as appropriate; p<0.05 was considered statistically significant.

### 3.5. Cell proliferation in the placenta is correlated with increased expression of AIFS in specific placental histological compartments

To investigate whether placental AIFS expression is associated with placental proliferation, we performed Pearson’s correlation analyses between MCM-7 positivity and βA-activin, α-inhibin, and follistatin immunoreactivity area and intensity in the syncytiotrophoblast, connective tissue, and fetal vessels (Fig 5).

**Figure 5.**
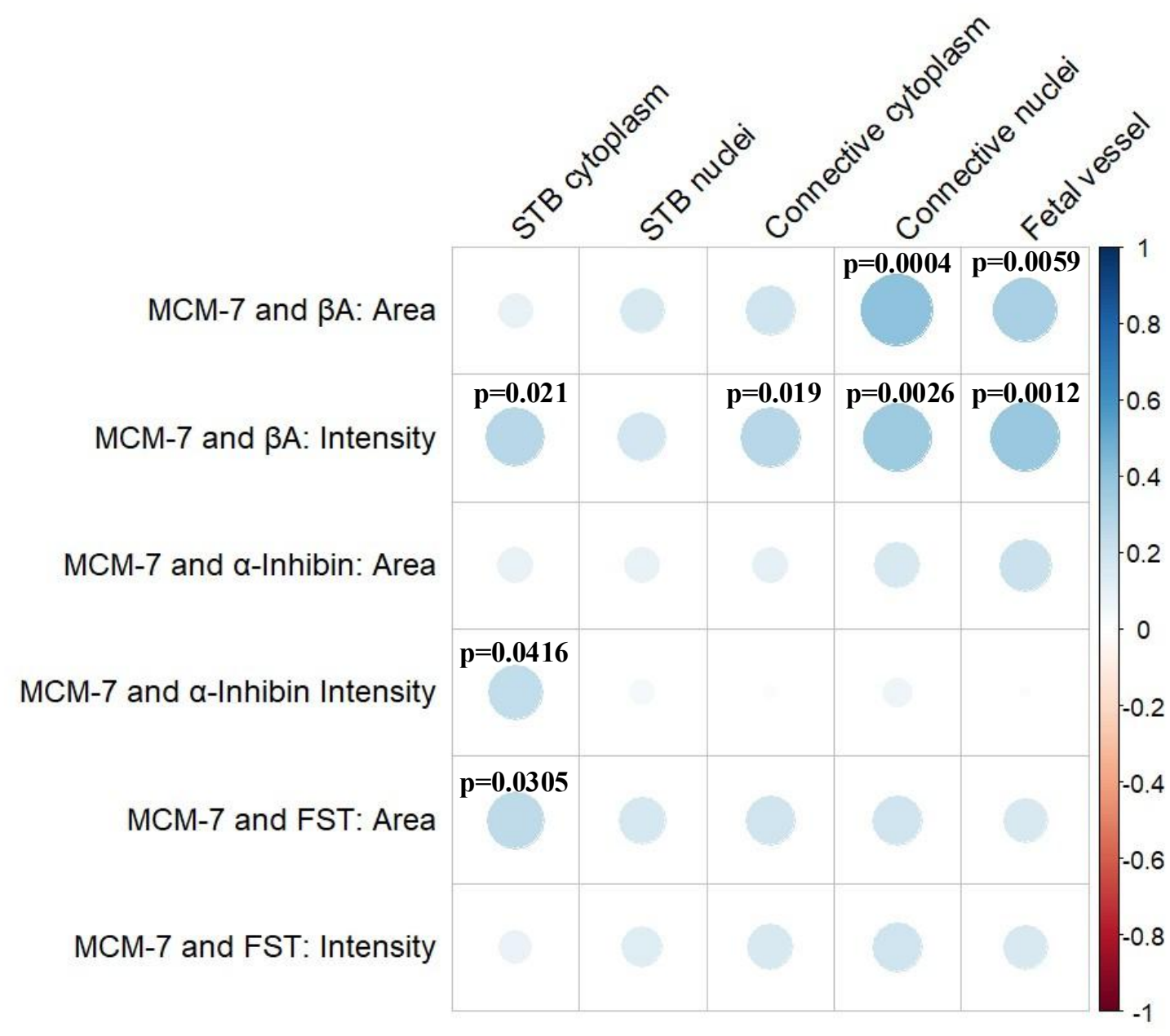
Placental AIFS immunoreactivity is positively correlated with MCM-7-positive nuclei in specific placental compartments. Correlation matrices showing the relationships between MCM-7-positive nuclei and the area and intensity of βA-activin (n=71), α-inhibin (n=72), and follistatin (n=72) immunoreactivity in the syncytiotrophoblast cytoplasm (SC), syncytiotrophoblast nucleus (SN), connective tissue cytoplasm (CC), connective tissue nucleus (CN), and fetal vessels (FV) across preterm with chorioamnionitis (PTC), preterm without chorioamnionitis (PT), and term (T) placentae. Only samples with complete paired data for both variables were included in each correlation analysis; therefore, sample sizes (n) varied across analysis. Circle size represents the strength of the correlation, with larger circles indicating stronger correlations. Blue indicates positive correlations and red indicates negative correlations. Statistically significant correlations (p<0.05) are marked with p-value. Correlation coefficients were calculated using Pearson’s or Spearman’s correlation test, as appropriate based on data distribution. Correlation matrices were generated using the corrplot package in R.

as positively correlated with MCM-7 positivity in the syncytiotrophoblast cytoplasm (p=0.021; r=0.274) and connective tissue (p=0.019; r=0.276). In the connective tissue nucleus, both immunoreactivity area (p=0.0004; r=0.406) and intensity (p=0.0026; r=0.353) were positively correlated with MCM-7 positivity. Similarly, positive correlations were observed between MCM-7 positivity and both immunoreactivity area (p=0.0059; r=0.324) and intensity (p=0.0012; r=0.376) in fetal vessels. For α-inhibin and follistatin, positive correlations with MCM-7 positivity were observed for immunoreactivity intensity and area respectively in the syncytiotrophoblast cytoplasm (α-inhibin: p=0.0416; r=0.241; follistatin: p=0.0305; r=0.255), but not in the other placental compartments analyzed.

### 3.6. Variation in placental proliferation is not associated with detectable changes in placental morphology

We investigated whether placental proliferative activity was associated with measurable histological changes in the placenta (Fig 6). Correlation analyses were performed between MCM-7 positivity and the volumetric proportions of placental structural constituents, including the syncytiotrophoblast, syncytial knots, connective tissue, and fetal vessels, in the PTC, PT, and T groups (n=68). The matched volumetric data were previously published by our group [21]. No significant correlations were identified, indicating that variation in placental proliferative activity in PTC was not associated with detectable changes in the relative proportions of the analyzed histological constituents.

**Figure 6.**
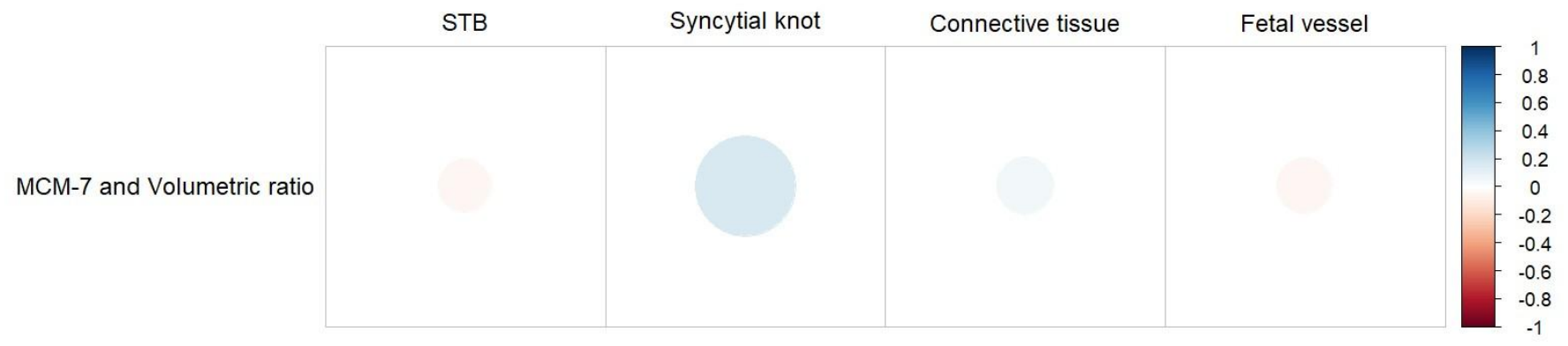
Placental volumetric proportions do not correlate with MCM-7-positive nuclei. Correlation matrices showing the relationships between placental volumetric proportions and MCM-7-positive nuclei in the syncytiotrophoblast, syncytial knots, connective tissue, and fetal vessels across preterm with chorioamnionitis (PTC), preterm without chorioamnionitis (PT), and term (T) groups (n=68). Only samples with complete paired data for both variables were included in each correlation analysis; therefore, sample sizes (n) varied across analysis. Larger circles indicate stronger correlations, whereas smaller circles indicate weaker correlations. Blue indicates positive correlations and red indicates negative correlations. No statistically significant correlations were detected (p>0.05). Correlation coefficients were calculated using Pearson or Spearman tests according to data distribution. Correlation matrices were generated using the corrplot package in R.

### 3.7. α-inhibin immunoreactivity in the syncytiotrophoblast is inversely correlated with the degree of inflammation present in the placenta at PT

We investigated the relationship between AIFS expression and placental inflammation by performing correlation analyses between the immunoreactivity area of βA-activin, α-inhibin, follistatin and MCM-7 and the placental inflammation summary score (n=63), based on previous work by our group [22] (Fig 7). This analysis aimed to explore the association between local regulatory factors and the inflammatory environment in placentas from PTC, PT, and T pregnancies (supplementary table 1). In PT placentas only, α-inhibin immunoreactivity area in the syncytiotrophoblast cytoplasm was negatively correlated with the placental inflammation summary score (p=0.008; q=0.04). No significant correlations were observed between placental inflammation and the immunoreactivity area of βA-activin or follistatin, or MCM-7 positivity.

**Figure 7.**
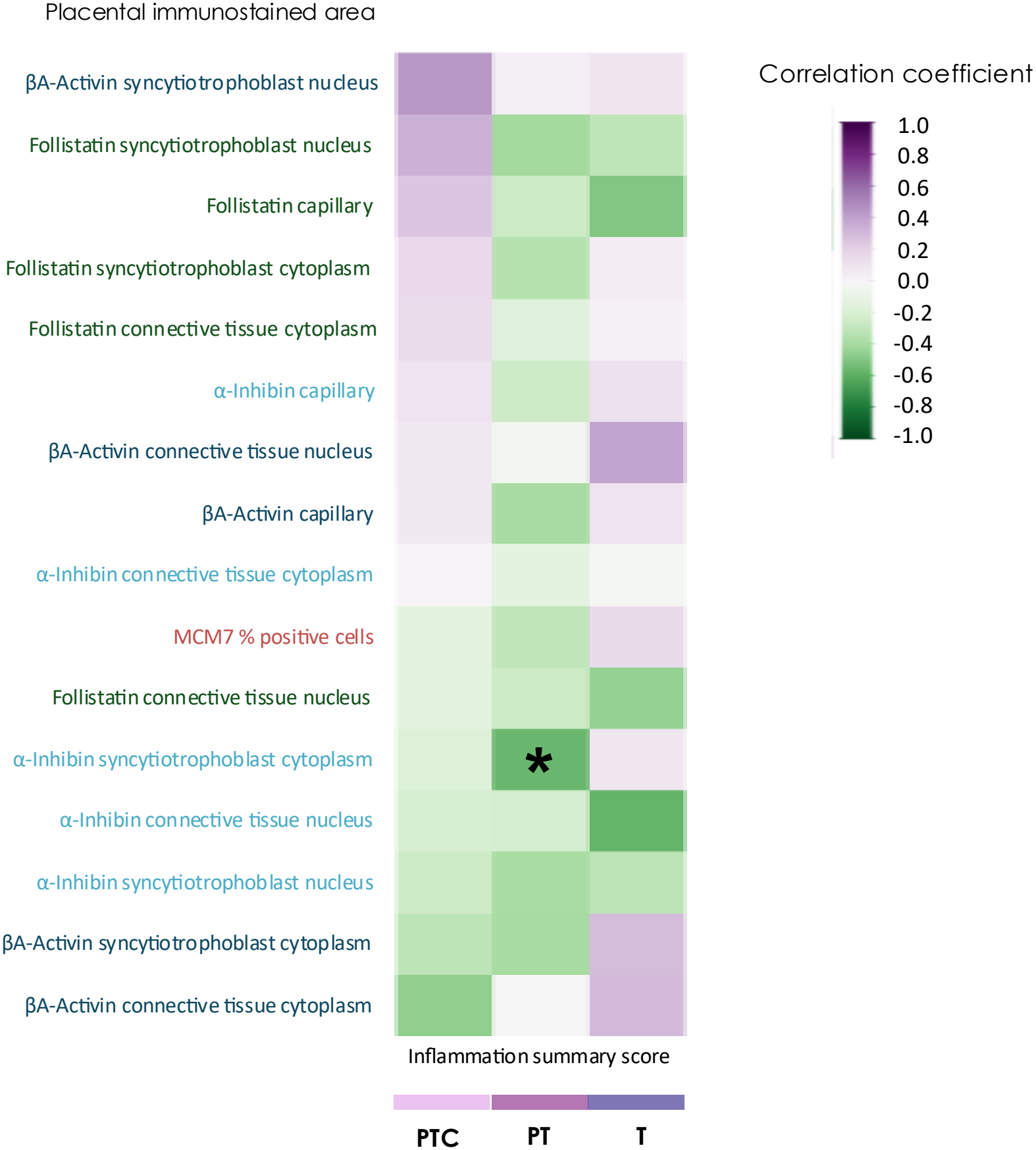
*α*-Inhibin immunoreactivity correlates negatively with placental inflammation in preterm placentae. Correlation matrices showing the relationships between the immunostained area of βA-activin, α-inhibin, follistatin, and MCM-7 and the summary placental inflammation score across preterm with chorioamnionitis (PTC), preterm without chorioamnionitis (PT), and term (T) groups (n=63), stratified by gestational age and infection status. Only samples with complete data for all nine analytes were included in the analysis. Correlation coefficients were calculated using Pearson’s correlation or Spearman’s rho according to data distribution. Statistically significant correlations (p<0.05) are marked with an asterisk. Among preterm pregnancies, α-inhibin immunostained area in the syncytiotrophoblast cytoplasm was negatively correlated with the summary placental inflammation score (Spearman’s rho, ρ = −0.56, q = 0.04). No significant correlations were found between placental inflammation and the immunostained areas of βA-activin, follistatin, or MCM-7.

### 3.8. βA-activin subunit was reduced in hypermature placentae

To investigate whether AIFS expression and placental proliferative activity are associated with placental maturity, we analyzed previously published data from our group [21], including placentas classified as normal, immature, or hypermature (Fig 8, A-F). The cytoplasmic immunoreactivity intensity of βA-activin in the connective tissue was lower in hypermature placentae than in normal (p=0.0273) and immature (p=0.0143) placentae (Fig 8-B). Similarly, βA-activin immunoreactivity area in fetal vessels was lower in hypermature than in immature placentae (p=0.0482) (Fig 8-B). No significant differences according to placental maturity were observed in the area or intensity of α-inhibin (Fig 8, C-D) or follistatin immunoreactivity (Fig 8, E-F), or in the percentage of MCM-7-positive nuclei (Fig 8-G).

**Figure 8.**
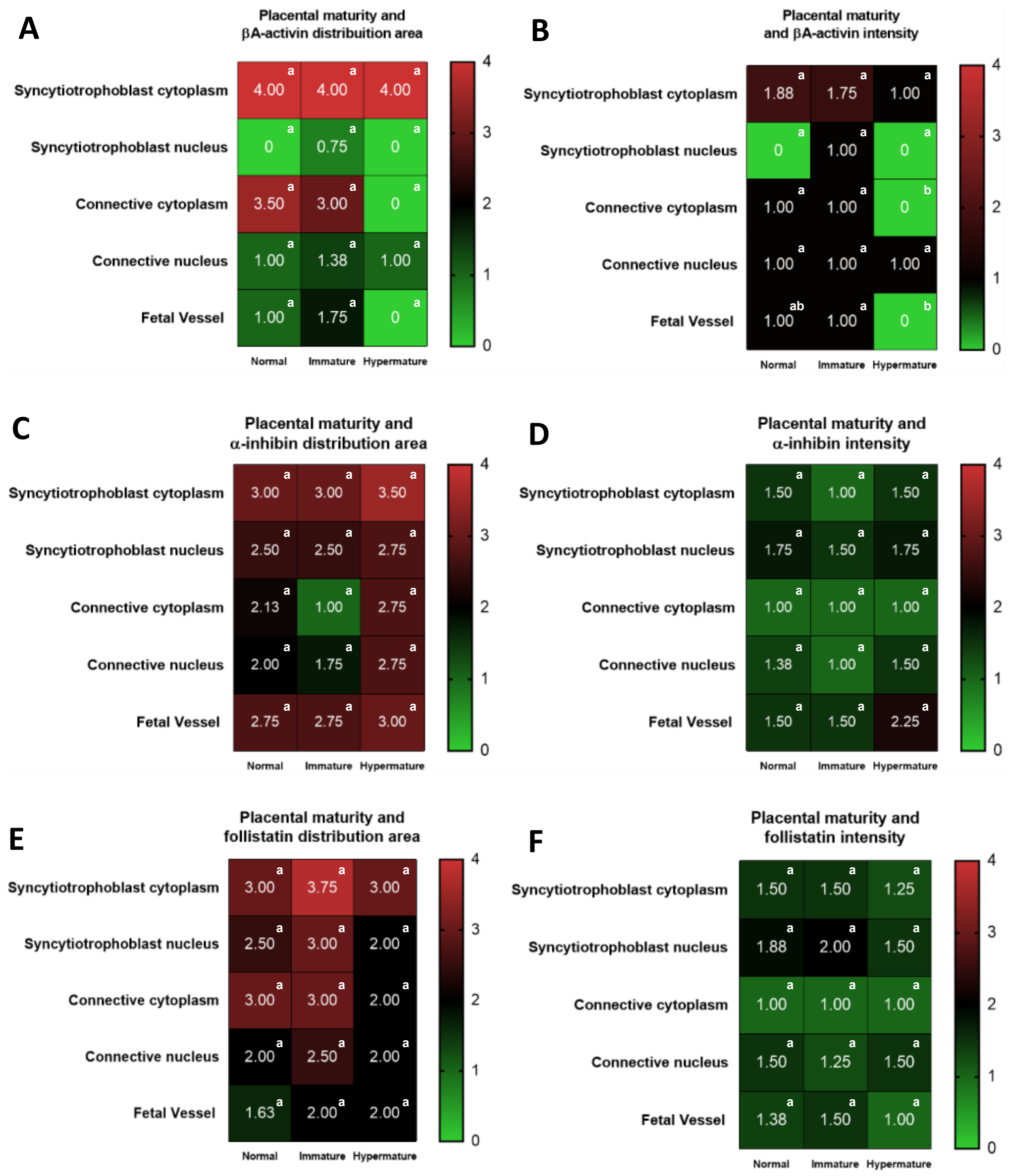
Placental hypermaturity reduced the expression of βA-activin subunit. Placental samples were categorized according to placental maturity [normal (n=44), immature (n=20), or hypermature (n=13)]. Comparisons among maturity groups were performed for βA-activin (A-B), α-inhibin (C-D), follistatin (E-F) and separately for each placental histological compartment: Syncytiotrophoblast cytoplasm (CS), syncytiotrophoblast nucleus (NS), connective tissue cytoplasm (CC), connective tissue nucleus (NC), and fetal vessels (VF). Statistical analysis was performed using the Kruskal-Wallis test followed by Dunn’s multiple comparisons post hoc test. (G) Correlation between the percentage of MCM-7-positive nuclei and placental maturity. Groups sharing the same letters (^aa^) are not significantly different, whereas different letters (^ab^) indicate statistically significant differences (p<0.05).

### 3.9. Placental AIFS variability is primarily associated with inflammation and gestational age

We performed PCA using the immunoreactivity area data of the AIFS components, MCM-7 positivity, and the placental inflammation summary score (Fig 9 and 10). When samples were grouped by maternal BMI, substantial overlap was observed among the UW, NW, OW, and OB groups (Fig 9-A, C and E), indicating no clear BMI-related pattern in the combined dataset. The loading plots (Fig 9-B, D and F) shows the variables that contributed the most to the variation in PC1 vs. PC2. Placental inflammation was also not strongly associated with a specific principal component in this analysis.

**Figure 9.**
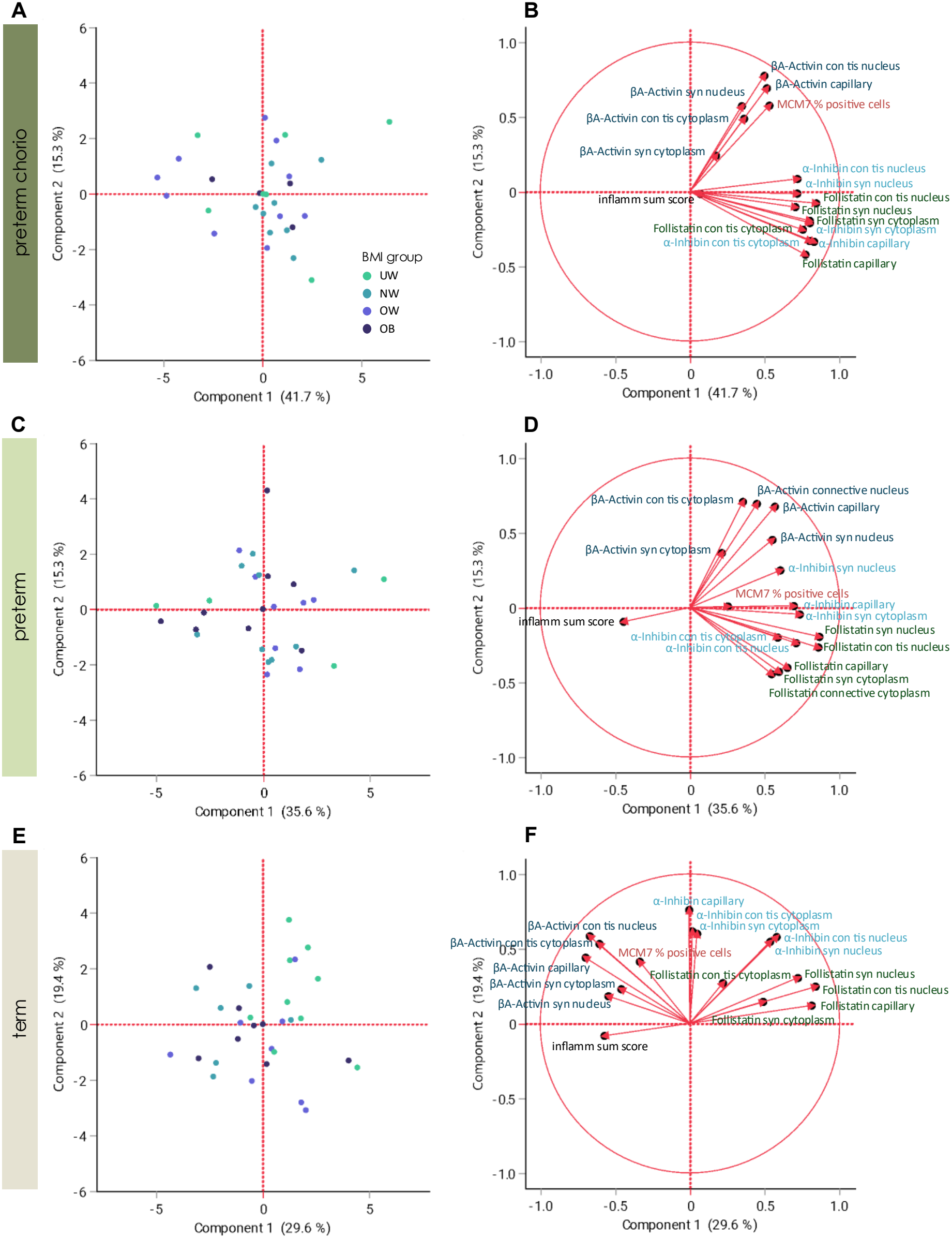
Placental inflammation and gestational age contribute more to overall variation than maternal BMI. Principal component analysis (PCA) of βA-activin, α-inhibin, follistatin, MCM-7, and the summary placental inflammation score. Score plots (A, C, E) show the distribution of samples according to the first two principal components, with colors representing maternal BMI categories: underweight (UW), normal weight (NW), overweight (OW), and obesity (OB). BMI groups largely overlap, with no clear separation according to maternal BMI. Loading plots (B, D, F) show the contribution of the measured variables to PC1 and PC2 across the syncytiotrophoblast (STB), connective tissue (CT), and fetal vessels (FV). The distribution of loadings indicates that placental inflammation and gestational age (PTB vs T) contribute more strongly to the overall variation than maternal BMI.

When samples were grouped by delivery status (Fig 10-A and B), PC1 and PC2 explained 28.3% and 16.9% of the total variance, respectively. The inflammation summary score contributed most strongly to PC1, whereas PC2 was more closely related to gestational age. PTC samples were separated from the PT and T groups along PC1, while PT and T samples largely overlapped. These findings indicate that placental inflammation, rather than maternal BMI, was the main factor distinguishing the samples, with gestational age contributing to a lesser extent. The AIFS and MCM-7 measurements contributed to both principal components, indicating that placental inflammation was associated with differences in AIFS immunoreactivity and cell proliferation.

**Figure 10.**
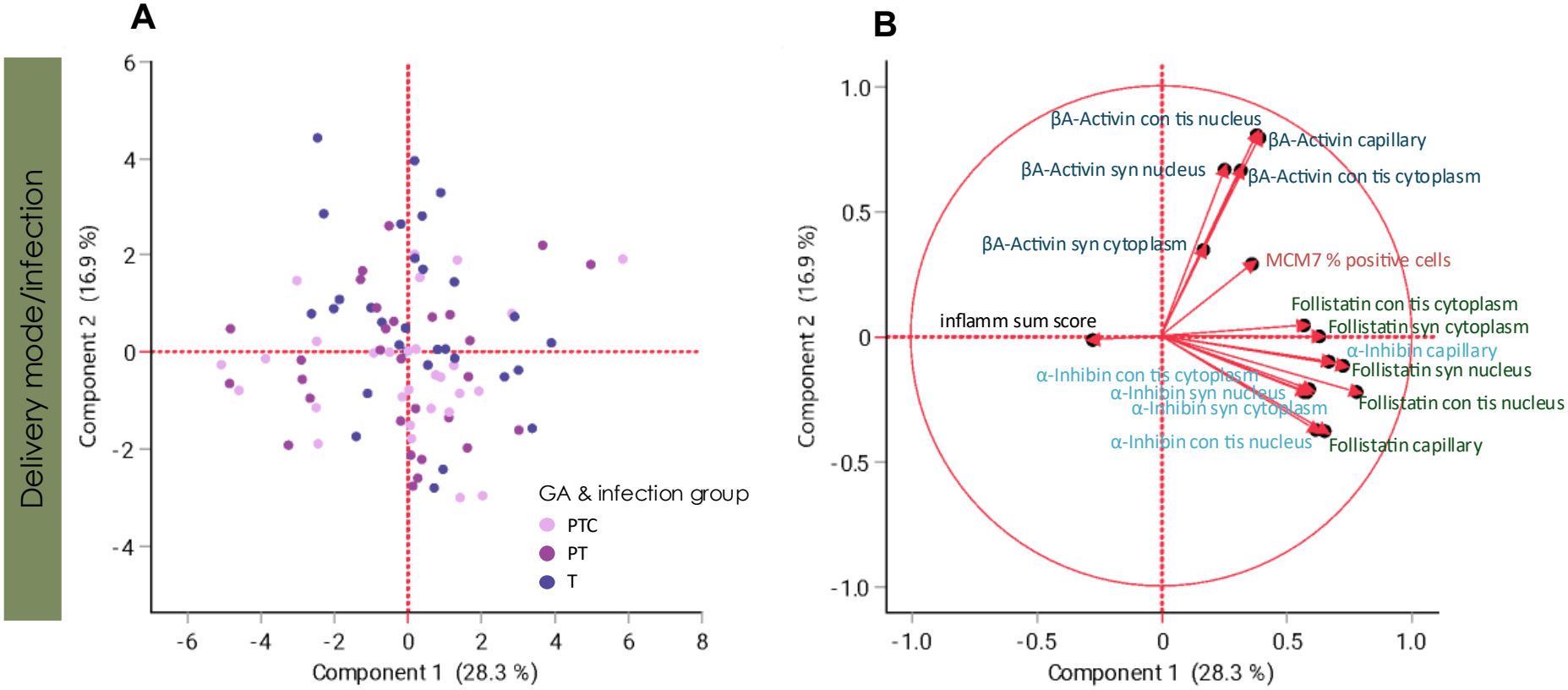
Placental inflammation contributes most strongly to the separation of preterm placentae in PCA. Principal component analysis (PCA) of βA-activin, α-inhibin, follistatin, MCM-7, and the summary placental inflammation score, with samples categorized as preterm with chorioamnionitis (PTC), preterm without chorioamnionitis (PT), and term (T) (n=68). The score plot (A) shows the distribution of samples according to PC1 and PC2, with PTC samples showing greater separation along PC1, whereas PT and T samples show greater overlap. The loading plot (B) shows the contribution of the measured variables to PC1 and PC2 across the syncytiotrophoblast (STB), connective tissue (CT), and fetal vessels (FV). The placental inflammation score contributes predominantly to PC1, whereas gestational age (PT vs. T) contributes more strongly to PC2. PC1 and PC2 explain 28.3% and 16.9% of the total variance, respectively.

## 4. DISCUSSION

The present study aimed to investigate how maternal pre-pregnancy BMI and chorioamnionitis influence the expression of AIFS components in human placentas from term and preterm deliveries. Additionally, we assessed the expression of the cell proliferation marker MCM-7 and its correlation with placental AIFS components to better understand placental responses to different maternal metabolic and inflammatory conditions.

We found that chorioamnionitis was associated with marked changes in placental AIFS immunoreactivity and cellular proliferation. Compared with T placentas, PTC showed lower βA-activin immunoreactivity in the syncytiotrophoblast, connective tissue, and fetal vessels. α-Inhibin syncytiotrophoblast immunoreactivity was higher in PT than T, while PTC showed reduced syncytiotrophoblast and increased connective-tissue nuclear immunoreactivity. Follistatin immunoreactivity varied by placental compartment, gestational age, and maternal BMI, but was reduced in PTC, particularly in the syncytiotrophoblast and connective tissue. PTC also showed more MCM-7-positive nuclei, with positive associations between MCM-7 and AIFS immunoreactivity in specific placental compartments. In PT, syncytiotrophoblast α-inhibin immunoreactivity was negatively associated with the placental inflammation score. PCA indicate that inflammatory status and gestational age (PTC vs T) contributed more to overall variation than maternal BMI. Together, these findings identify chorioamnionitis-associated inflammation as a major driver of altered placental AIFS immunoreactivity and cellular proliferation in PTB.

In PTC placentae, βA-activin immunoreactivity was reduced in the syncytiotrophoblast, connective tissue, and fetal vessels. Because the βA-subunit is shared by activin A, activin AB, and inhibin A dimers, these findings cannot be attributed to a single ligand. The reduced βA-activin immunoreactivity may result from changes in activin/inhibin-related regulatory signaling pathways sensitive to chorioamnionitis. Manohar-Sindhu et al. showed that inflammatory stimulation increased activin A production in endothelial and perivascular cells, including placental pericytes, and was associated with reduced endothelial tubulogenesis and vessel formation [37]. In our study, the reduction in βA-activin immunoreactivity in fetal blood vessels, together with the changes observed in the syncytiotrophoblast and connective tissue, suggests that chorioamnionitis may affect βA-related signaling across different placental compartments. In addition, the higher number of MCM7-positive nuclei in PTC placentae, together with the positive associations between MCM7 and AIFS immunoreactivity, also points to a connection between placental inflammation, proliferative activity, and AIFS regulation in PTB. Activin signaling, particularly through the type II activin receptor ACVR2A, has been implicated in trophoblast proliferation and invasion [12], indicating that changes in activin-related signaling are associated with the altered proliferative activity observed in chorioamnionitis. Similarly, increased placental inflammation together with reduced Activin A mRNA expression has been reported in pregnancies complicated by fetal death [27]. Furthermore, PCA further showed that inflammatory status contributed substantially to the overall pattern of placental variation, whereas maternal BMI had a more limited contribution. Taken together, these findings point to an association between altered βA-activin immunoreactivity, placental inflammation, and proliferative activity in PTB.

In contrast, α-inhibin immunoreactivity was higher in PT than in PTC and T placentas, particularly in the syncytiotrophoblast. Because inhibin can counteract activin signaling, this pattern may represent a response to the altered inflammatory environment associated with the different causes of PTB. The positive associations between α-inhibin and MCM7 in the syncytiotrophoblast further suggest that changes in inhibins regulation occur alongside placental proliferative activity. However, these correlations do not establish a direct role for α-inhibin in promoting proliferation. Instead, they may reflect coordinated changes involved in placental adaptation and remodeling during PTB. PCA also identified α-inhibin and MCM7 as part of the overall pattern of variation, supporting a relationship between AIFS regulation and proliferative activity. In term placentas, higher α-inhibin immunoreactivity in women with underweight may indicate additional modulation by maternal nutritional status, although the biological significance of this finding remains unclear.

Follistatin immunoreactivity was reduced in the syncytiotrophoblast and connective tissue of PTC placentas compared with PT and T. In the connective tissue, follistatin immunoreactivity was also lower in PT than in T, suggesting that PTB is associated with reduced placental follistatin, which is further reduced by chorioamnionitis. Follistatin is an extracellular physiological antagonist of activin, thus reduced follistatin may alter the balance of locally active activin signaling pathways, which may be further impaired by chorioamnionitis. These findings are consistent with previous evidence that reduced follistatin may affect trophoblast survival and tissue remodeling, including increased apoptosis and impaired migration and invasion [38,39]. In the present study, the positive correlation between follistatin and MCM7 in the syncytiotrophoblast cytoplasm indicates that changes in follistatin immunoreactivity occur alongside changes in placental proliferative activity. This association could also be attributed indirectly to responses to a local pro-inflammatory environment rather than a direct effect of follistatin on cell proliferation. Accordingly, PCA placed follistatin within the multivariate pattern associated with placental inflammation and proliferative activity, particularly in PTC placentas, which reinforces the notion that placental follistatin expression is impacted by inflammation and may be involved in the placental proliferative control in chorioamnionitis.

Overall, our findings suggest that chorioamnionitis is associated with a shift in the local regulation of activin signaling in the placenta. The reduction in βA-activin and follistatin, together with compartment-specific changes in α-inhibin, indicates that inflammation is accompanied by changes in the balance of AIFS expression rather than a uniform alteration of a single AIFS component. These changes occurred simultaneously with increased MCM7-positive nuclei and correlations between AIFS components and proliferative activity, suggesting that altered activin regulation may be part of the placental response to inflammation and tissue remodeling in PTB. Taken together, these findings point to placental inflammation as the main modulator of AIFS expression in PTB placentas.

Maternal BMI was more strongly associated with changes in placental follistatin immunoreactivity, particularly in PT placentas, where obese women showed lower follistatin intensity than women with normal weight. This may indicate that maternal metabolic status influences placental regulation of this activin antagonist, consistent with previous evidence that adverse metabolic states can alter AIFS components [1]. In term placentas, follistatin also showed different patterns across BMI categories, with lower cytoplasmic immunoreactivity in OW/OB and higher nuclear immunoreactivity in UW, further increasing evidence that nutritional status may modulate follistatin differently depending on the maternal metabolic condition. In contrast, these BMI-related differences were not observed in PTC placentas, where the inflammatory environment appeared to have a stronger influence on follistatin.

PTC placentas showed increased MCM7-positive nuclei, indicating greater proliferative activity in chorioamnionitis. To our knowledge, this is the first study to use MCM7 as a proliferation marker in human placentae affected by preterm birth and chorioamnionitis. MCM7 may offer an advantage over the more commonly used Ki-67 because it is directly involved in the initiation and progression of DNA replication and is detected in cells that have entered the replication process. In contrast, although Ki-67 is a well-established marker of proliferating cells, its precise role in cell proliferation remains incompletely understood [34]. Lobato et al. also found higher MCM7 labeling indices than Ki-67 in human cervical lesions, supporting its greater sensitivity for detecting proliferative cells [34]. This may represent a cellular response to the inflammatory environment, although the present data cannot establish whether it reflects tissue repair or adaptation [40]. In our study, MCM7 did not differ across maternal BMI groups, suggesting that proliferative activity was more closely associated with infection/inflammation than with maternal metabolic status. The increased proliferation observed in PTC may therefore represent an attempt to maintain placental tissue function in the face of inflammation, although it was not sufficient to prevent preterm birth.

When placental maturity was evaluated in relation to AIFS expression, βA-activin immunoreactivity was reduced in hypermature placentae, particularly in the connective tissue compared with normal and immature placentae, and in fetal vessels compared with immature placentae. Activin-related signaling contributes to trophoblast differentiation and invasion, vascular development, and tissue remodeling [41,42]. Recent studies have reported increased *INHBA* expression and activin A secretion in association with placental cellular senescence, a state in which cells cease dividing but remain metabolically active and release signaling molecules that can affect the surrounding tissue. Activin A has been identified as one of these secreted molecules in placentae affected by preeclampsia [43,44], while *INHBA* expression has also been associated with gestational age and placental senescence-related transcriptional changes [45]. These findings concern cellular senescence rather than histological placental hypermaturity and are not directly comparable with the reduced βA-activin immunoreactivity observed in our study. Nevertheless, they highlight the context-dependent involvement of activin-related pathways in placental cellular maturation and senescence. Our group previously showed that placental hypermaturity was more frequent in PTC (40.7%) than in PT (10.3%) and T (0%) placentae [21]. This association raises the possibility that chorioamnionitis-related inflammation is linked to altered placental maturation and βA-activin immunoreactivity. Whether this reduction contributes to accelerated villous maturation or reflects changes associated with inflammation remains to be determined.

A strength of this study is the integrated analysis of AIFS immunoreactivity, placental inflammation, placental morphology and cell proliferation across PTC, PT, and T placentas, while also considering maternal BMI and different placental compartments. Examining these factors together provided a broader view of how inflammation, prematurity, maternal characteristics, and placental AIFS are related. However, some limitations must be accounted for. Because this was an observational study based on placentas collected at a single time point, the findings show associations but cannot establish cause and effect. Immunohistochemistry provides an estimate of immunoreactivity rather than absolute protein values; however, the use of Western blot would not have allowed analysis in different placental compartments. In addition, the βA-activin antibody detects the βA subunit shared by activin A, activin AB, and inhibin A, so the findings cannot be attributed to one specific activin member. Finally, BMI stratification, although biologically relevant, resulted in smaller groups, which may have limited the detection of additional differences. Despite these limitations, this study provides a unique integrated view of placental AIFS immunoreactivity in relation to inflammation, proliferative activity, morphology, prematurity, and maternal BMI, using human placental tissue and examining these features across distinct placental compartments. In addition, several clinical differences between the groups should also be considered when interpreting these findings. Women who delivered preterm had lower maternal weight and gestational weight gain than those who delivered at term, and preterm pregnancies, particularly those complicated by chorioamnionitis, had greater exposure to antibiotics, glucocorticoids, and tocolytics [21,46]. These differences may have contributed directly or indirectly to the placental changes observed in this study.

## 5. CONCLUSIONS

We conclude that placental AIFS immunoreactivity is altered in PTB, particularly with the presence of chorioamnionitis. PTC placentae showed reduced βA-activin and follistatin immunoreactivity, and also increased MCM-7-positive nuclei, showing that AIFS immunoreactivity was associated with proliferation in specific placental compartments. Maternal BMI had more limited effects, with follistatin showed the greatest number of significant differences across maternal BMI categories. Even though βA-activin was not altered across BMI groups it was reduced in the more inflamed hypermature placentae. PCA further showed that placental inflammation and gestational age (PTB vs T) accounted for more of the overall variation than BMI. Together, these findings indicate that placental AIFS immunoreactivity is more closely associated with placental inflammation and gestational age than with maternal BMI, while its relationship with proliferative status varies across placental compartments. Functional studies are needed to determine whether these changes contribute to placental dysfunction or reflect an adaptive response to inflammation.

## Supporting information

Supplementary table 1. Correlation coefficient (Pearson or Spearman) between the inflammation summary score

## Data Availability

All data produced in this work are contained in the manuscript.

## CREDIT AUTHORSHIP CONTRIBUTION STATEMENT

**Nycolle I S Souza:** formal analysis, writing (original draft, review and editing). **Luana A B Silva:** investigation, writing (review and editing). **Bruno G Anjos:** investigation, writing (review and editing). **Cherley B V Andrade:** investigation, writing (review and editing). **Hailey Scott:** formal analysis, writing (review and editing). **Alice M Ribeiro**: writing (review and editing). **Fernando M Reis:** provided reagents, writing (review and editing). **Kristin L Connor**: formal analysis, supervision, writing (review and editing). **Enrrico Bloise:** supervision, writing (review and editing), project administration.

## DECLARATION OF GENERATIVE AI AND AI-ASSISTED TECHNOLOGIES IN THE MANUSCRIPT PREPARATION PROCESS

ChatGPT Plus (OpenAI, GPT-6) was used for language editing and stylistic refinement and to develop R scripts for graphical visualization of existing results. No research data were provided to the AI tool, which was not used for data collection, statistical analysis or interpretation of results. All statistical analyses were performed independently by the authors using GraphPad Prism 8 and JMP. AI-assisted content and scripts were thoroughly reviewed.

