## Supplementary table 1. Correlation coefficient (Pearson or Spearman) between the inflammation summary score for "Chorioamnionitis and maternal body mass index modulate the activin-inhibin-follistatin system in preterm placentae"

| | Correlation coefficient | | | |
|---|---|---|---|---|
| | Pearson | Spearman’s ρ | p-value | q-value |
| **Preterm with chorioamnionitis** | | | | |
| Staining area | | | | |
| **βA-Activin** | | | | |
| Syncytiotrophoblast cytoplasm | - | -0.31 | 0.28 | 0.50 |
| Syncytiotrophoblast nucleus | - | 0.45 | 0.11 | 0.28 |
| Connective tissue cytoplasm | - | -0.45 | 0.10 | 0.27 |
| Connective tissue nucleus | - | 0.08 | 0.78 | 0.91 |
| Capillary | - | 0.08 | 0.78 | 0.91 |
| **α-Inhibin** | | | | |
| Syncytiotrophoblast cytoplasm | - | -0.18 | 0.51 | 0.71 |
| Syncytiotrophoblast nucleus | -0.24 | - | 0.36 | 0.76 |
| Connective tissue cytoplasm | 0.02 | - | 0.95 | 0.96 |
| Connective tissue nucleus | -0.21 | - | 0.44 | 0.88 |
| Capillary | - | 0.11 | 0.68 | 0.84 |
| **Follistatin** | | | | |
| Syncytiotrophoblast cytoplasm | - | 0.17 | 0.54 | 0.73 |
| Syncytiotrophoblast nucleus | 0.35 | - | 0.19 | 0.63 |
| Connective tissue cytoplasm | 0.16 | - | 0.56 | 0.93 |
| Connective tissue nucleus | -0.13 | - | 0.63 | 0.93 |
| Capillary | 0.26 | - | 0.32 | 0.70 |
| % of positive cells | | | | |
| **MCM7** | - | -0.13 | 0.67 | 0.84 |
| **Preterm** | | | | |
| Staining area | | | | |
| **βA-Activin** | | | | |
| Syncytiotrophoblast cytoplasm | - | -0.40 | 0.08 | 0.22 |
| Syncytiotrophoblast nucleus | - | 0.04 | 0.85 | 0.94 |
| Connective tissue cytoplasm | - | 0.003 | 0.99 | 0.99 |
| Connective tissue nucleus | - | -0.04 | 0.87 | 0.94 |
| Capillary | - | -0.40 | 0.08 | 0.22 |
| **α-Inhibin** | | | | |
| Syncytiotrophoblast cytoplasm | - | -0.56 | **0.008** | **0.04** |
| Syncytiotrophoblast nucleus | - | -0.39 | 0.08 | 0.23 |
| Connective tissue cytoplasm | -0.13 | - | 0.58 | 0.93 |
| Connective tissue nucleus | - | -0.22 | 0.35 | 0.56 |
| Capillary | - | -0.25 | 0.28 | 0.50 |
| **Follistatin** | | | | |
| Syncytiotrophoblast cytoplasm | - | -0.34 | 0.14 | 0.32 |
| Syncytiotrophoblast nucleus | -0.41 | - | 0.07 | 0.48 |
| Connective tissue cytoplasm | -0.15 | - | 0.50 | 0.93 |
| Connective tissue nucleus | -0.25 | - | 0.27 | 0.70 |
| Capillary | - | -0.25 | 0.28 | 0.50 |
| % of positive cells | | | | |
| **MCM7** | - | -0.30 | 0.19 | 0.40 |
| **Term** | | | | |
| Staining area | | | | |
| **βA-Activin** | | | | |
| Syncytiotrophoblast cytoplasm | - | 0.30 | 0.22 | 0.44 |
| Syncytiotrophoblast nucleus | - | 0.11 | 0.68 | 0.84 |

| | | | | |
|---|---|---|---|---|
| Connective tissue cytoplasm | - | 0.31 | 0.21 | 0.42 |
| Connective tissue nucleus | - | 0.40 | 0.10 | 0.27 |
| Capillary | - | 0.12 | 0.65 | 0.82 |
| **α-Inhibin** | | | | |
| Syncytiotrophoblast cytoplasm | - | 0.09 | 0.70 | 0.85 |
| Syncytiotrophoblast nucleus | - | -0.32 | 0.18 | 0.39 |
| Connective tissue cytoplasm | - | -0.02 | 0.93 | 0.96 |
| Connective tissue nucleus | - | -0.57 | 0.01 | 0.050 |
| Capillary | - | 0.13 | 0.60 | 0.78 |
| **Follistatin** | | | | |
| Syncytiotrophoblast cytoplasm | - | 0.06 | 0.82 | 0.93 |
| Syncytiotrophoblast nucleus | - | -0.31 | 0.20 | 0.40 |
| Connective tissue cytoplasm | - | 0.04 | 0.87 | 0.94 |
| Connective tissue nucleus | - | -0.45 | 0.056 | 0.18 |
| Capillary | - | -0.50 | 0.03 | 0.13 |
| % of positive cells | | | | |
| **MCM7** | - | 0.16 | 0.54 | 0.73 |

Data are presented as Pearson's correlation coefficient or Spearman's rho ($\rho$), accompanied by the p-value and the p-value adjusted for the false discovery rate (q). $p/q<0.05$. ($n=63$).
